# Motor Extinction After Stroke: Bimanual Testing Unmasks Right-Hemisphere Motor Deficits

**DOI:** 10.64898/2026.12.03.26369626

**Authors:** Luisa Stoeckli, Aurora Pierantozzi, Manon Germann, Jil Toman, Jana Moos, Maria Siegenthaler, Georg Kägi, Thomas R Schneider

**Author notes:** Corresponding author: Thomas R Schneider, MD.

## Abstract

**BACKGROUND:** Following stroke, patients may show preserved contralesional motor function during unimanual use yet exhibit disproportionate impairment during bimanual tasks—a phenomenon termed motor extinction (ME). We quantified ME using grip dynamometry and finger tapping and examined clinical and anatomical correlates.

**METHODS:** In this prospective observational study, we assessed unimanual and bimanual grip force and target-directed tapping in 137 participants (43 left-hemisphere stroke [Stroke L], 45 right-hemisphere stroke [Stroke R], 49 reference participants). For each task, we calculated a contralesional motor-extinction index (MEI) as (bimanual − unimanual)/(bimanual + unimanual) and compared MEIs between stroke groups and hand-matched reference participants. MEIs below fifth-percentile reference limits were classified as abnormal. Mixed-effects models assessed group, hand, and execution-condition effects on raw performance. Sensitivity analyses examined whether unimanual deficits accounted for bimanual impairment. Spearman correlations assessed cross-task concordance and associations with perceptual neglect, motor neglect, and hemiparesis. Atlas-based lesion–symptom mapping investigated neural correlates.

**RESULTS:** Stroke R patients showed greater grip-force ME than reference participants (MEI relative effect 0.73; 95% CI, 0.61 to 0.84; Holm-adjusted *P*<0.001), and 15/40 (37.5%) had abnormal MEIs. Mixed-effects models confirmed excess contralesional grip-force deterioration during bimanual action (−1.84 kgf; 95% CI, −3.01 to −0.67; Holm-adjusted *P*=0.004), which was not explained by unimanual weakness alone. The tapping MEI group difference in Stroke R patients did not survive Holm correction (adjusted *P*=0.051); 8/25 (32.0%) had abnormal MEIs. Stroke L patients showed no significant MEI group differences on either task. MEIs showed little cross-task concordance and weak or inconsistent associations with motor and spatial neglect. Greater right precentral lesion involvement was associated with grip-force ME.

**CONCLUSIONS:** Motor extinction may be under-recognized after right-hemisphere stroke. Bimanual grip dynamometry offers a practical quantitative assessment of ME. Future studies should establish whether grip-force ME testing identifies clinically meaningful bimanual disability and improves post-stroke assessment and neurorehabilitation planning.

## 1. Introduction

Following stroke, contralesional upper-limb motor function may remain relatively preserved during unimanual use yet exhibit disproportionate impairment during simultaneous bimanual action—a phenomenon termed motor extinction (ME)^1–3^. Because routine clinical examinations predominantly evaluate each limb in isolation, motor extinction may escape detection. Given that most activities of daily living depend on coordinated bimanual action^4^, identifying this covert deficit is critical for capturing the true extent of functional motor impairment and guiding targeted neurorehabilitation. Motor extinction is closely related to motor neglect—the underuse of the contralesional limb not accounted for by primary sensorimotor deficits^3,5^. Its putative neural mechanisms include impaired motor intention, bilateral action-plan competition, and altered motor attention^2,6^.

Previous research has evaluated motor extinction largely through repetitive finger movements. In acute right-hemisphere stroke (cohorts of 88 and 93 patients), investigators assessed motor extinction using repetitive counter clicking, linking it to superior temporal dysfunction^7^ and distinguishing hand- from space-referenced forms related to temporal and parietal white-matter damage^8^. In a single patient, motor extinction was present during continuous bimanual circle drawing but no longer detectable with discrete tapping at nine months^2^.

Identifying motor extinction requires distinguishing pathological deficits from physiological phenomena. In healthy individuals, maximal bimanual grip strength shows a small physiological bilateral deficit, most evident in the dominant hand^9^. In patients with stroke, interpreting simultaneous bimanual performance is further complicated by divergent findings across tasks: maximal paretic grip force can be enhanced during simultaneous bimanual effort^10^, and the paretic hand’s relative contribution can increase in submaximal power grip^11^, whereas rapid repetitive movements show pronounced motor extinction during simultaneous bimanual action^7,8^. Because bimanual decrements occur physiologically and stroke responses span from facilitation to extinction, a raw bimanual decline alone does not indicate pathological ME, but must be evaluated relative to empirical reference limits.

However, we found no standardized clinical protocol with normative reference limits for identifying motor extinction in individual patients. Moreover, few studies have examined the cross-task concordance of motor extinction, its relationship to clinical motor neglect, spatial neglect, and hemiparesis, or its neuroanatomical lesion correlates. Here, we evaluated motor extinction in stroke patients across two distinct motor paradigms: maximal isometric grip dynamometry and target-directed finger tapping requiring rapid spatial accuracy. Deficits were quantified at the group level and classified at the individual level using empirical limits derived from hand-matched reference participants. Furthermore, we assessed concordance across tasks, tested relationships with clinical motor neglect, spatial neglect, and hemiparesis, and mapped critical neuroanatomical correlates via lesion–symptom mapping. We hypothesized that motor extinction would (1) be more prevalent and severe following right-hemisphere stroke^7,8^, (2) not be fully explained by unimanual motor impairment or conventional spatial neglect^3,5,6^, and (3) exhibit task-dependent expression reflecting the divergent demands of static force generation versus dynamic repetitive tapping^2,10,11^.

## 2. Methods

### 2.1 Study design and participants

This prospective, single-center observational study was conducted at the Department of Neurology, HOCH Health Ostschweiz, Cantonal Hospital of St. Gallen, Switzerland, between May 2023 and May 2025. Patients with first-ever unilateral acute ischemic stroke were eligible within 14 days of stroke onset; all were assessed within 10 days, most within the first 5 days.

Inclusion criteria were age ≥18 years, unilateral ischemic stroke confirmed by CT or MRI without relevant lesions in the contralateral hemisphere, a laterality quotient ≥0 on the four-item Edinburgh Handedness Inventory–Short Form^12^, the ability to hold a glass of water with either hand separately, and sufficient cognitive and language abilities to provide written informed consent and complete study procedures. Patients with hemianopia were excluded.

The reference cohort comprised neurologically healthy adults, age-matched to the stroke cohort at the group level, and patients with transient ischemic attack whose symptoms had completely resolved and whose follow-up MRI showed no ischemic lesion. For lateralized comparisons, contralesional left-hand performance after right-hemisphere stroke (Stroke R) was compared with reference left-hand performance, and contralesional right-hand performance after left-hemisphere stroke (Stroke L) with reference right-hand performance.

The Ethics Committee of Eastern Switzerland approved the study (BASEC No. 2023-00545). All participants provided written informed consent, and the study complied with the Declaration of Helsinki. Reporting followed the Strengthening the Reporting of Observational Studies in Epidemiology (STROBE) statement^13^.

### 2.2 Motor-extinction paradigms

Motor extinction was assessed by comparing contralesional motor output during simultaneous bimanual and unimanual execution^2^. For each task, we quantified motor extinction using the participant-level motor-extinction index (MEI),

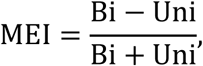

where Bi and Uni denote bimanual and unimanual motor output, respectively. Lower MEIs indicate greater deterioration during bimanual execution.

#### 2.2.1 Grip Dynamometry

We measured bilateral isometric grip strength using a digital dynamometer with a 40-kg spring (KERN MAP 80K1S; KERN & SOHN GmbH, Balingen, Germany). Grip force was recorded in kilogram-force (kgf; displayed as kg by the device). Following standard clinical posture^14^, participants sat with the shoulder adducted, elbow flexed to 90°, and forearm neutral, while the examiner supported the device base. After a demonstration, participants performed three maximal-effort trials per hand in each condition (unimanual and bimanual) with standardized encouragement and 15-second rest breaks. Trial-level peak forces entered linear mixed-effects models. Mean peak force across valid trials served as the primary metric, with maximum force and force variability as secondary measures.

#### 2.2.2 Target-Directed Finger Tapping

We assessed repetitive finger tapping on a centrally positioned 14-inch Lenovo ThinkVision M14t-series touchscreen. We presented visual targets and recorded touch responses using custom MATLAB scripts (R2019a) with Psychtoolbox-3^15–17^. Participants sat at a table or bedside approximately 50 cm from the screen, tapping comfortably with an extended arm (elbow angle ∼145–160°). Two 30-mm diameter circular targets were displayed symmetrically 90 mm from the screen midline (180 mm apart; Figure 1). Participants completed 30-second trials, tapping as rapidly and accurately as possible within the targets. The primary outcome was the count of strictly target-valid taps (≤15 mm Euclidean distance from target center). An effort-valid tap count (broader tolerance: ≤25 mm or both coordinates within 4 trial-specific median absolute deviations of the median) served as a sensitivity metric for attempted output despite spatial inaccuracy. Secondary outcomes included intertap-interval variability, spatial deviation, 2D dispersion, and early versus late 15-second epochs (0–15 s vs. 15–30 s) to assess motor fatigability. Finger tapping was assessed on a separate, later day than grip dynamometry. Tapping data were unavailable for some participants because testing could not be completed before discharge or transfer, or because of technical recording failures.

**Figure 1:**
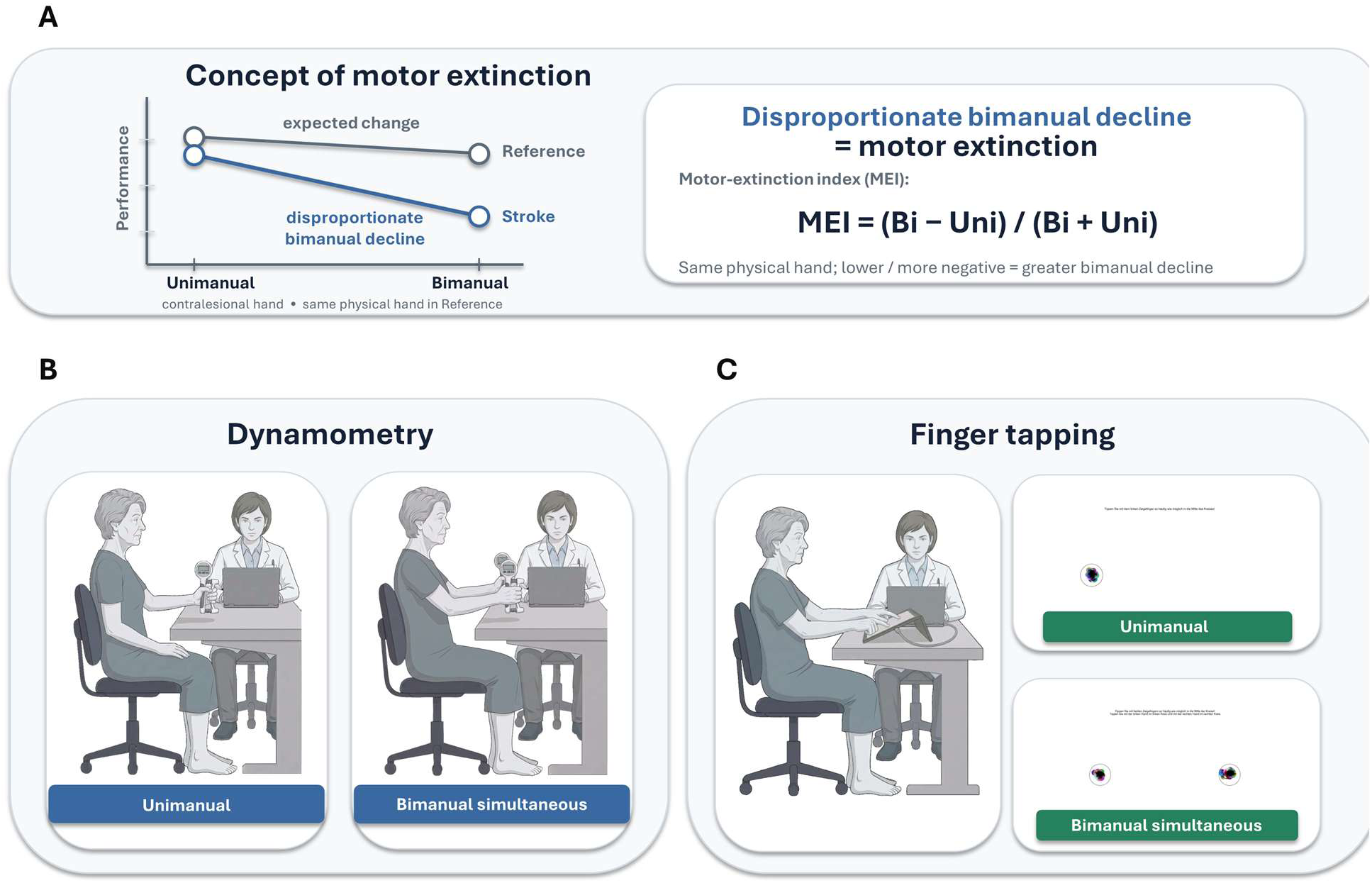
Motor-extinction concept and assessment tasks. **A**, Motor extinction was defined as greater contralesional deterioration from unimanual to bimanual performance than in hand-matched reference participants. **B**, Dynamometry measured grip force during unimanual and bimanual gripping. **C**, Finger Tapping measured target-valid taps during 30-second unimanual and bimanual trials.

### 2.3 Statistical analyses

Behavioural analyses were performed in R version 4.6.1^18^. Linear mixed-effects models were fitted using *lme4*^19^, Kenward–Roger small-sample inference was implemented via *pbkrtest*^20,21^, and estimated marginal means and planned contrasts were obtained using *emmeans*^22^.

#### 2.3.1 Participant-level motor-extinction outcomes

For each task, contralesional motor extinction indices (MEIs) were compared against hand-matched reference distributions (left-hemisphere stroke vs. right hand; right-hemisphere stroke vs. left hand) using two-sided Brunner–Munzel tests^23^, with Holm adjustment across the two tests within each task.

To identify motor extinction at the individual level, empirical lower reference limits were derived per hand from the reference cohort. The 5th percentile served as the primary 95% lower reference limit, with the 1st percentile retained as a conservative 99% threshold. Patients scoring below the hand-specific fifth-percentile reference limit were classified as having an abnormal MEI. Proportions with abnormal MEIs were calculated alongside Wilson 95% confidence intervals.

#### 2.3.2 Primary mixed-effects models

Raw trial-level grip force and 30-second strict target-valid tap counts were analyzed using linear mixed-effects models with fixed effects for group (Reference, Stroke L, Stroke R), physical hand, execution condition (unimanual vs. bimanual), and their interactions. Prespecified contrasts estimated the stroke-minus-reference difference in bimanual-minus-unimanual change for each lesion-side group against the physical-hand-matched reference hand, using Kenward–Roger degrees of freedom and Holm correction across the two lesion sides within each task. Detailed model specifications, repetition adjustment, random-effects structures, and omnibus tests are reported in the Supplemental Methods.

#### 2.3.3 Sensitivity analyses

To assess whether unimanual performance accounted for bimanual deficits, we modeled bimanual performance as a function of same-hand unimanual performance, group (stroke vs. reference), and their interaction, restricting analyses to unimanual performance values observed in both groups. For dynamometry, we used a mixed-effects model of individual grip-force measurements, adjusting for repetition number and including a participant random intercept. Finger tapping (strict target-valid taps) was analyzed using participant-level linear regression with HC3 standard errors^24^. We compared group-specific slopes and estimated stroke–reference differences in bimanual performance at the 25th, 50th, and 75th percentiles within this shared range. To assess sensitivity to spatial-accuracy criteria, we repeated tapping MEI group comparisons, individual abnormality classification, and mixed-effects analyses using effort-valid tap counts.

#### 2.3.4 Clinical associations and cross-task concordance

We examined associations of contralesional dynamometry and finger tapping MEIs with clinical motor neglect, visuospatial neglect, and motor impairment separately by lesion side using Spearman rank correlations with 2,000 bootstrap percentile 95% confidence intervals. Motor neglect was assessed using the bedside scale by Migliaccio et al.^25^ and a study-specific four-item therapist-rated Motor Neglect Evaluation derived from the same scale. Spatial neglect was assessed using line-bisection Endpoint Weighting Bias^26,27^ and adjusted mean hit positions from the Bells^28,29^ and Apples^29,30^ cancellation tests. Spatial scores were oriented so that higher values indicated greater contralesional neglect. Motor impairment was assessed using the contralesional arm Motricity Index^31^.

To examine whether associations with clinical motor-neglect scores differed by lesion side after accounting for motor impairment, we fitted linear models for each task and motor-neglect scale. Standardized MEIs were regressed on standardized clinical scores, lesion side, their interaction, and contralesional arm Motricity Index. We reported lesion-side-specific adjusted slopes and interaction effects using HC3 robust inference^24^.

Cross-task concordance was assessed using Spearman correlations between primary MEIs across stroke patients overall and separately by lesion side. Agreement in individual abnormality classification, defined by hand-matched fifth-percentile reference limits, was assessed using 2 × 2 contingency tables, percentage agreement, and unweighted Cohen *κ*. All analyses were exploratory, with nominal inference without multiplicity adjustment.

#### 2.3.5 Lesion–symptom mapping

Stroke lesions were delineated on clinical CT or MRI scans by two raters (A.P., T.R.S.), reviewed by a radiologist (M.G.), and disagreements resolved by consensus. Lesion masks were normalized to 1-mm isotropic MNI152 space using SPM12^32^, with modality-specific registration including the Clinical Toolbox for CT^33^. Binary masks were resampled using nearest-neighbour interpolation and visually quality-controlled. Analyses were stratified by lesion hemisphere.

Region-of-interest lesion–symptom mapping (ROI-LSM) quantified regional lesion load (proportion of each ROI lesioned) using LPBA40^34^, Neuromorphometrics^35^, and Mori white-matter regions^36^ atlases. Within each lesion hemisphere and task, contralesional MEI was regressed on regional lesion load, adjusting for total lesion volume, age, and sex. Regions with nonzero lesion load in at least three participants were tested using 1,000 two-sided Freedman–Lane permutations^37^, with maximum-statistic family-wise error correction within each task × atlas × lesion-side family.

Complementary multivariate sparse canonical correlation analysis for neuroimaging (SCCAN) was performed using LESYMAP^38^, separately for each task and lesion hemisphere. Voxels lesioned in at least 10% of participants were included, and MEIs were adjusted for total lesion volume, age, and sex. Sparseness was optimized using 4-fold cross-validation repeated six times. Solutions were retained for anatomical interpretation only when the cross-validated correlation met *P* < 0.05 and the resulting map contained nonzero voxel weights. Further methodological details are provided in the Supplemental Methods.

## 3. Results

### 3.1 Cohort characteristics

Of the 137 participants, 43 had left-hemisphere stroke (Stroke L), 45 had right-hemisphere stroke (Stroke R), and 49 were reference participants (37 age-matched healthy controls; 12 participants with transient ischaemic attack; Table 1). For the primary MEI analyses, paired contralesional unimanual and bimanual Dynamometry measurements were available from 42 Stroke L and 40 Stroke R participants. Corresponding Finger Tapping measurements were available from 32 and 25 participants, respectively. Detailed analytical sample sizes are reported in Supplementary Table S1.

**Table 1.** Data are median [IQR] or n (%), unless otherwise indicated. Kruskal–Wallis tests compare age and unimanual grip force across all three cohorts; Wilcoxon rank-sum tests compare stroke-only continuous variables, including conventional neglect measures, between Stroke L and Stroke R; and Fisher’s exact tests compare categorical distributions, with conventional neglect measures compared between stroke groups. Lesion-imaging rows indicate usable normalized lesion masks and the CT- or MRI-based lesion delineation; Reference cells for stroke-only characteristics (stroke severity, lesion characteristics, vascular territory, apraxia, contralesional Motricity, and conventional neglect) are structurally not applicable. P values are exploratory and unadjusted for multiple comparisons. ACA indicates anterior cerebral artery; AICA, anterior inferior cerebellar artery; AST, Apraxia Screen of TULIA^46^; CT, computed tomography; EWB, endpoint weighting bias; IQR, interquartile range; MCA, middle cerebral artery; MRI, magnetic resonance imaging; NIHSS, National Institutes of Health Stroke Scale^47^; PCA, posterior cerebral artery; PICA, posterior inferior cerebellar artery; Reference, neurologically healthy adults and resolved transient ischaemic attack without MRI-confirmed lesion; SCA, superior cerebellar artery; Stroke L, left-hemisphere stroke; Stroke R, right-hemisphere stroke; and TULIA, Test of Upper Limb Apraxia. Participant characteristics.

| **Characteristic** | **Reference**, N = 49 | **Stroke L**, N = 43 | **Stroke R**, N = 45 | **P value** |
|---|---|---|---|---|
| Demographics and timing |  |  |  |  |
| Age, years | 68.3 [63.8; 77.0] | 68.1 [59.0; 73.9] | 73.3 [62.7; 79.3] | 0.169 |
| Sex, female | 23 (47%) | 14 (33%) | 17 (38%) | 0.358 |
| Days since event |  | 3 [1; 4] | 3 [2; 4] | 0.620 |
| Stroke severity |  |  |  |  |
| NIHSS at admission |  | 3.0 [1.0; 7.0] | 4.0 [2.0; 8.0] | 0.665 |
| NIHSS 24 hours |  | 1.0 [0.0; 2.0] | 1.0 [0.0; 2.0] | 0.577 |
| Lesion characteristics |  |  |  |  |
| Lesion volume, mL |  | 4.5 [1.6; 14.4] | 10.1 [2.0; 23.6] | 0.279 |
| Lesion imaging |  |  |  |  |
| Usable normalized lesion mask |  | 42 (98%) | 43 (96%) |  |
| CT-based lesion delineation |  | 9 (21%) | 12 (27%) |  |
| MRI-based lesion delineation |  | 33 (77%) | 31 (69%) |  |
| Vascular territory |  |  |  |  |
| MCA |  | 32 (74%) | 38 (84%) | 0.296 |
| PCA |  | 8 (19%) | 6 (13%) | 0.568 |
| ACA |  | 2 (4.7%) | 1 (2.2%) | 0.612 |
| PICA |  | 1 (2.3%) | 4 (8.9%) | 0.361 |
| AICA |  | 1 (2.3%) | 0 (0%) | 0.489 |
| SCA |  | 1 (2.3%) | 0 (0%) | 0.489 |
| Motor function and apraxia |  |  |  |  |
| Apraxia Screen of TULIA, ipsilesional |  | 12.0 [12.0; 12.0] | 12.0 [10.0; 12.0] | 0.308 |
| Apraxia (AST < 9) |  | 2 (4.9%) | 3 (7.0%) | >0.999 |
| Motricity Index arm, contralesional |  | 100.0 [85.0; 100.0] | 100.0 [85.0; 100.0] | 0.753 |
| Unimanual grip force, left hand, kgf | 25.5 [18.9; 36.2] | 27.3 [18.4; 37.0] | 19.7 [12.7; 29.5] | 0.003 |
| Unimanual grip force, right hand, kgf | 27.8 [19.2; 37.7] | 25.1 [18.1; 36.6] | 25.6 [17.3; 31.3] | 0.348 |
| Conventional neglect |  |  |  |  |
| Bells: targets missed |  | 2.0 [1.0; 5.0] | 4.0 [1.0; 9.0] | 0.259 |
| Bells: adjusted mean position of hits |  | 0.000 [-0.009; 0.006] | 0.007 [0.000; 0.052] | 0.025 |
| Bells: egocentric neglect present |  | 3 (8.1%) | 9 (22%) | 0.121 |
| Apples: targets missed |  | 1.0 [0.0; 3.0] | 3.0 [0.0; 9.0] | 0.055 |
| Apples: adjusted mean position of hits |  | 0.000 [-0.001; 0.004] | 0.000 [-0.004; 0.009] | 0.758 |
| Apples: allocentric score |  | 0.0 [0.0; 0.0] | 0.0 [0.0; 1.0] | 0.003 |
| Line bisection: classic error, mm |  | -0.2 [-1.9; 1.6] | 1.6 [-1.1; 5.3] | 0.025 |
| Line bisection: endpoint weighting bias (EWB) |  | -0.001 [-0.039; 0.040] | 0.048 [-0.012; 0.113] | 0.010 |
| Conventional neglect present |  | 7 (18%) | 15 (37%) | 0.084 |

### 3.2 Grip-force motor extinction is frequent after right-hemisphere stroke

Patients with right-hemisphere stroke had lower contralesional grip-force motor-extinction indices (MEIs), indicating greater deterioration during bimanual than unimanual gripping, compared with hand-matched reference participants (Brunner–Munzel relative effect 0.73, 95% CI 0.61 to 0.84; Holm-adjusted *P*<0.001; Figure 2, panel A; Supplementary Table S2). Individually, 15 of 40 (37.5%) patients had grip-force MEIs below the hand-matched fifth-percentile reference limit. Patients with left-hemisphere stroke showed no significant difference in grip-force MEIs compared with reference participants (relative effect 0.56, 95% CI 0.43 to 0.68; Holm-adjusted *P*=0.367).

**Figure 2:**
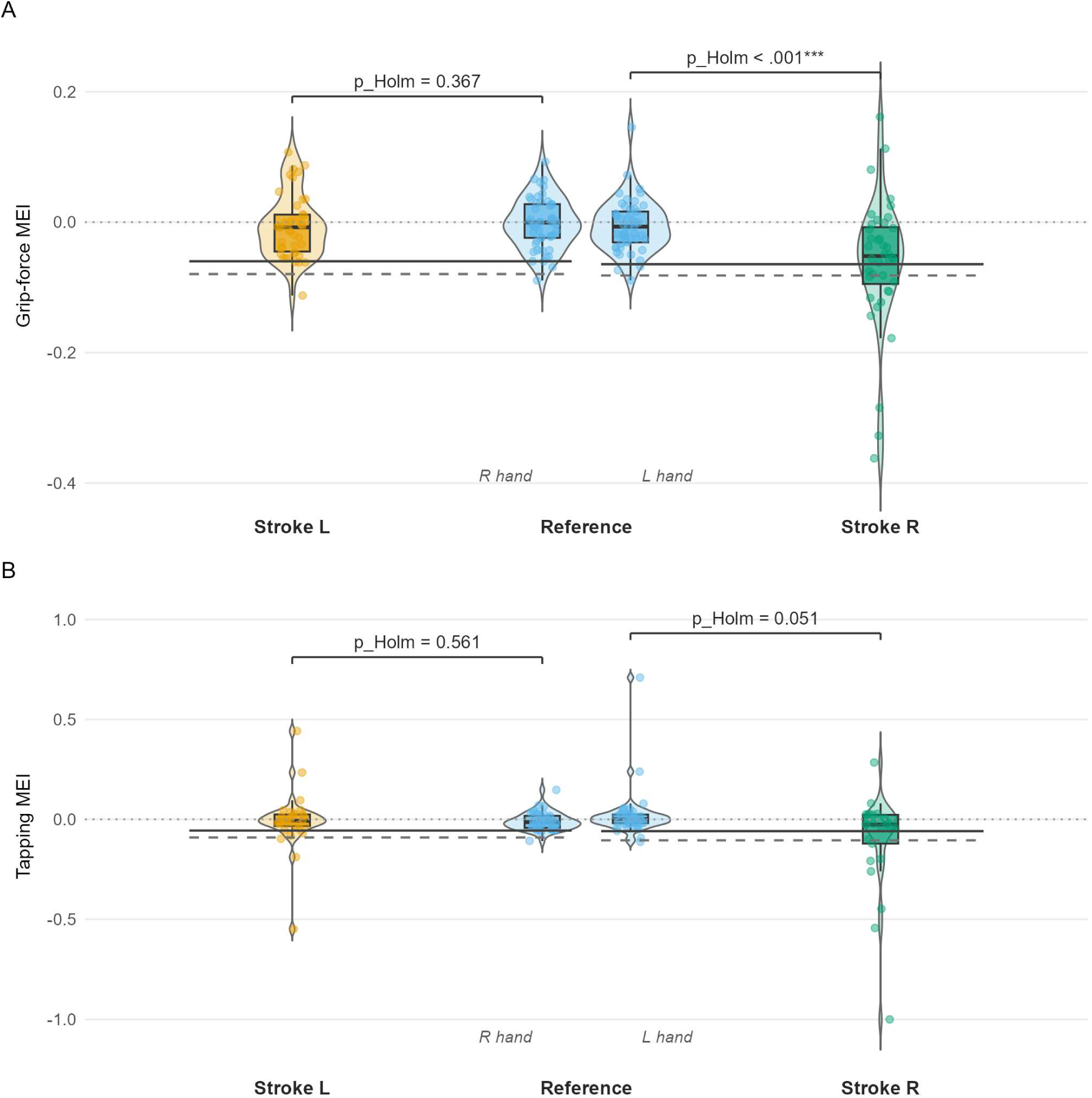
Participant-level motor-extinction outcomes. The motor-extinction index (MEI) was defined as (bimanual − unimanual)/(bimanual + unimanual). **A**, Grip-force MEI. **B**, Strict tap-count MEI. Lower values indicate greater deterioration during bimanual action and therefore greater motor-extinction severity. Violins, boxplots, and jittered points show participant-level distributions. Solid and dashed horizontal lines indicate the lower 95% reference limit (empirical fifth percentile) and descriptive lower 99% reference limit (empirical first percentile), respectively. A dotted horizontal line at 0 marks no difference between bimanual and unimanual performance. Brackets show Brunner–Munzel comparisons with Holm adjustment across lesion sides within each task. Reference indicates neurologically healthy adults and resolved transient ischaemic attack without MRI-confirmed lesion; Stroke L, left-hemisphere stroke (contralesional right hand vs. reference right hand); and Stroke R, right-hemisphere stroke (contralesional left hand vs. reference left hand).

After Holm correction, contralesional strict target-valid tap-count MEIs did not differ significantly between patients with right-hemisphere stroke and hand-matched reference participants, although the unadjusted comparison showed significantly lower MEIs after right-hemisphere stroke, indicating greater deterioration during bimanual tapping (Brunner–Munzel relative effect 0.68, 95% CI 0.52 to 0.83; unadjusted *P*=0.026; Holm-adjusted *P*=0.051; Figure 2, panel B; Supplementary Table S2). Individually, 8 of 25 (32.0%) patients had tap-count MEIs below the hand-matched fifth-percentile reference limit. Patients with left-hemisphere stroke showed no significant difference in tap-count MEIs compared with reference participants (relative effect 0.46, 95% CI 0.32 to 0.60; Holm-adjusted *P*=0.561). In the effort-valid tap-count sensitivity analysis, neither stroke group differed significantly from reference participants (Stroke R: relative effect 0.59, 95% CI 0.43 to 0.74; Holm-adjusted *P*=0.511; Supplementary Table S2). Additional participant-level outcomes are reported in Supplementary Figure S1 and Table S2.

### 3.3 Repeated-measures analysis shows greater contralesional grip-force deterioration after right-hemisphere stroke

In the trial-level grip-force mixed model, patients with right-hemisphere stroke showed greater contralesional grip-force deterioration from unimanual to bimanual gripping than hand-matched reference participants (stroke-minus-reference difference in bimanual-minus-unimanual change, −1.84 kgf; 95% CI −3.01 to −0.67 kgf; Holm-adjusted *P*=0.004; Figure 3, panel B; Supplementary Table S3). No significant difference was observed after left-hemisphere stroke (−0.14 kgf; 95% CI −1.30 to 1.03 kgf; Holm-adjusted *P*=0.815; Figure 3, panel A).

**Figure 3:**
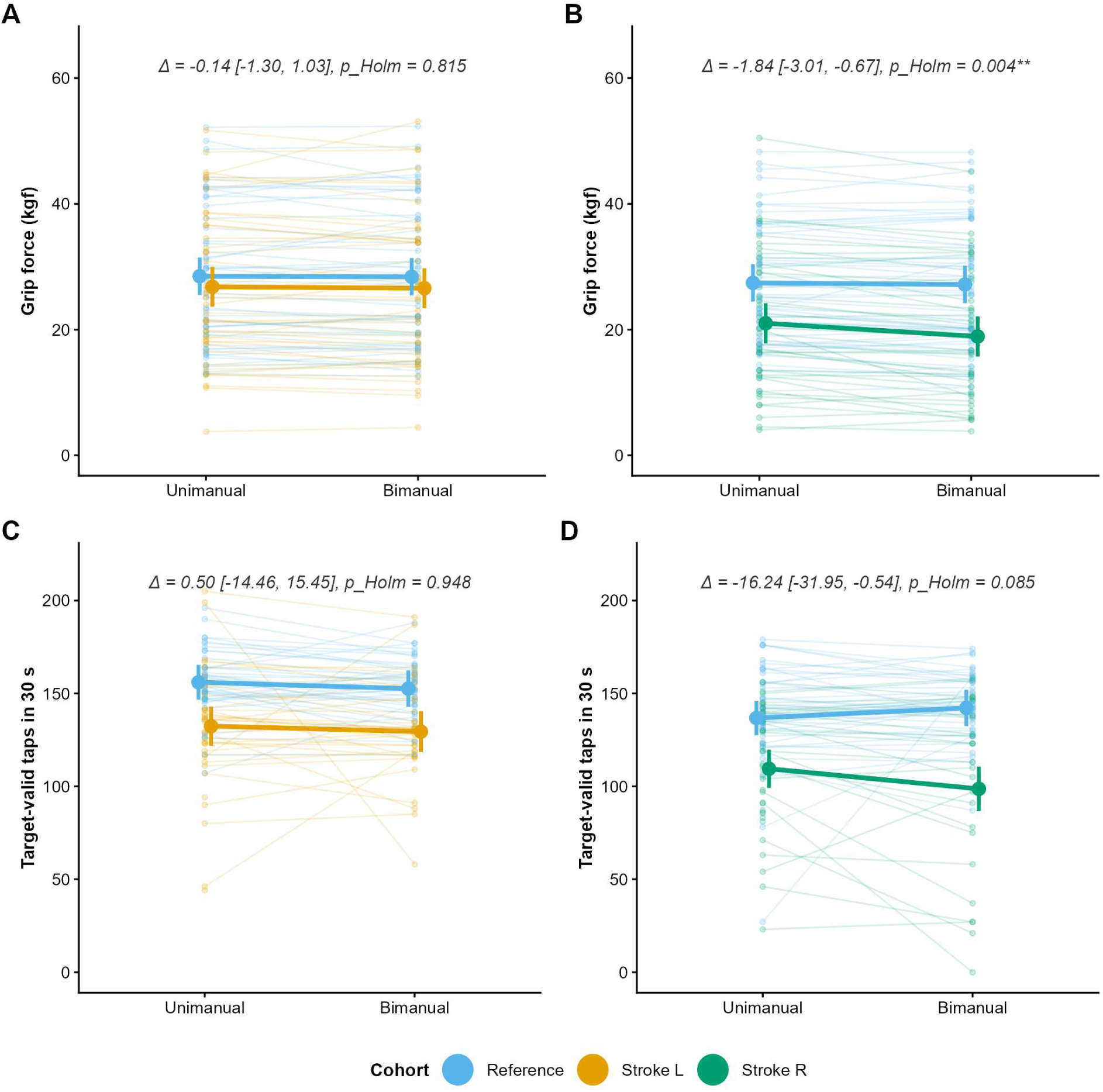
Unimanual and bimanual motor performance after stroke. A, **B**, Grip force after left-hemisphere (Stroke L; right hand) and right-hemisphere stroke (Stroke R; left hand), respectively, compared with hand-matched reference participants (neurologically healthy adults and resolved transient ischaemic attack without MRI-confirmed lesion). **C, D**, Strict target-valid tap counts during 30-second trials for the corresponding comparisons. Faint points and lines show individual observations; prominent points, lines, and intervals show model-estimated means and 95% confidence intervals. Annotations report stroke-minus-reference differences in bimanual-minus-unimanual change (95% confidence intervals; Holm-adjusted *P* values). Holm correction was applied across the two lesion-side contrasts within each task.

In the trial-level mixed model of strict target-valid tap counts, patients with right-hemisphere stroke showed significantly greater contralesional deterioration from unimanual to bimanual tapping than hand-matched reference participants before multiplicity correction, but not after Holm adjustment (stroke-minus-reference difference in bimanual-minus-unimanual change, −16.24 taps; 95% CI −31.95 to −0.54 taps; unadjusted *P*=0.043; Holm-adjusted *P*=0.085; Figure 3, panel D; Supplementary Table S3). No significant difference was observed after left-hemisphere stroke (0.50 taps; 95% CI −14.46 to 15.45 taps; Holm-adjusted *P*=0.948; Figure 3, panel C). In the effort-valid tap-count sensitivity analysis, neither stroke group differed significantly from reference participants (Stroke R: −6.30 taps; 95% CI −20.21 to 7.62 taps; Holm-adjusted *P*=0.746; Supplementary Table S3). Full model estimates, variance components, and omnibus fixed-effect tests for both tasks are reported in Supplementary Table S4.

### 3.4 Excess bimanual grip-force deterioration persists at comparable unimanual strength

In a sensitivity analysis restricted to the overlapping range of unimanual grip strength, patients with right-hemisphere stroke generated less contralesional grip force during bimanual gripping than hand-matched reference participants. At the median unimanual strength within this range, the stroke-minus-reference difference was −2.03 kgf (95% CI −3.05 to −1.01 kgf; nominal *P*<0.001; Supplementary Figure S2; Supplementary Table S5). No significant difference was observed after left-hemisphere stroke.

For Finger Tapping, patients with right-hemisphere stroke also had fewer contralesional strict target-valid taps during bimanual tapping at the median unimanual tap count within the overlapping range (stroke-minus-reference difference, −18.49 taps; 95% CI −30.84 to −6.15 taps; nominal *P*=0.004; Supplementary Figure S2; Supplementary Table S5). No significant difference was observed after left-hemisphere stroke.

### 3.5 Motor extinction shows limited cross-task concordance and task-specific clinical associations

Among patients with both primary MEIs available, Dynamometry and Finger Tapping MEIs showed little correlation (n = 56, *ρ* = 0.064, nominal *P*=0.641), including within each lesion-side group (Figure 4, panel B). Classification against hand-matched fifth-percentile reference limits showed little chance-corrected agreement (Cohen *κ* = 0.047), with only 3 patients classified as abnormal on both tasks (Figure 4, panel C).

**Figure 4:**
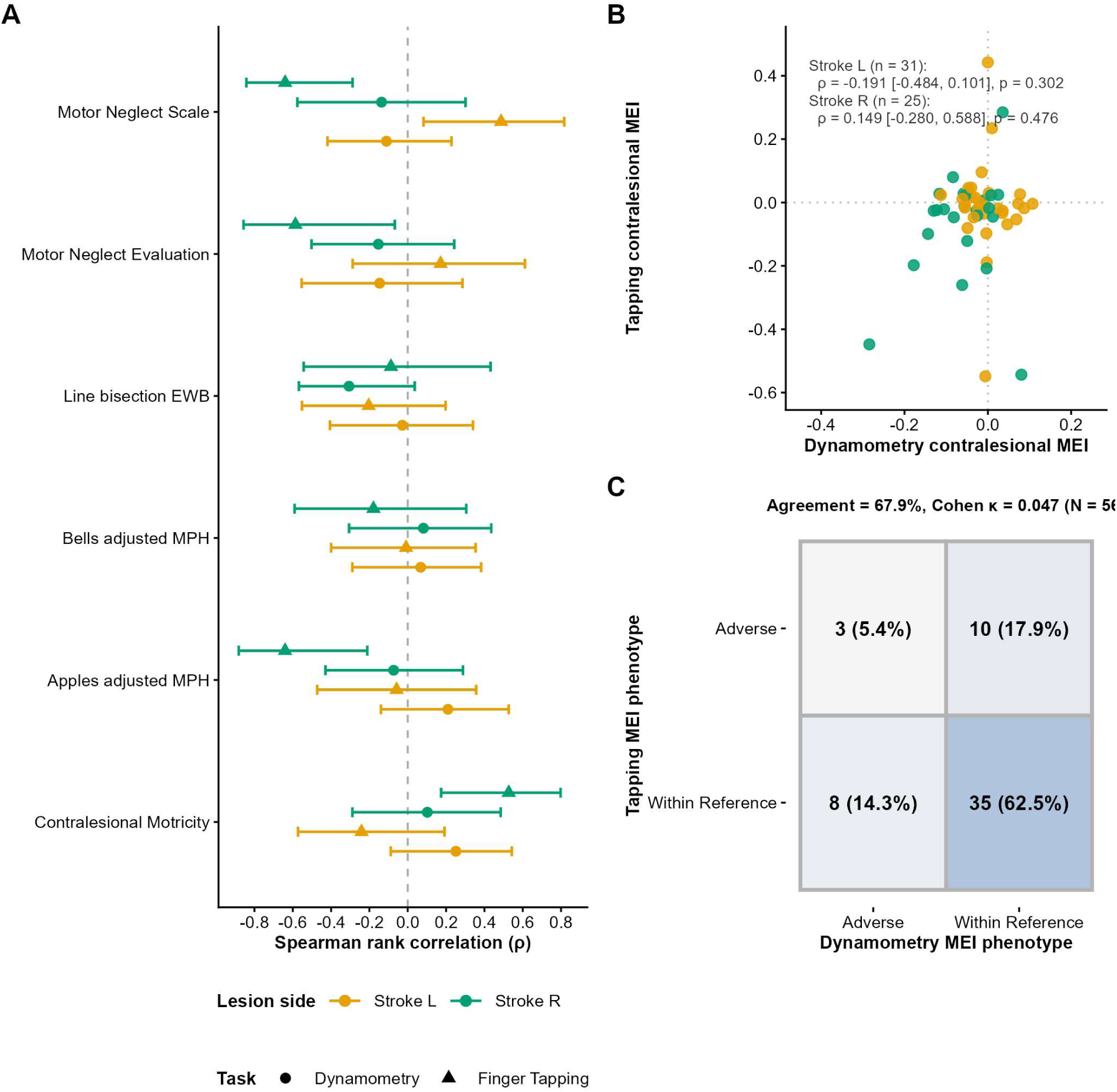
Clinical associations and cross-task concordance of motor extinction. **A**, Spearman correlations of Dynamometry and Finger Tapping motor-extinction indices (MEIs) with clinical motor-neglect scores (Motor Neglect Scale, Motor Neglect Evaluation), spatial-neglect measures (line-bisection endpoint weighting bias [EWB], Bells and Apples mean position of hits [MPH]), and contralesional arm Motricity Index. Stroke L is shown in gold and Stroke R in green. Points and error bars indicate correlations (ρ) and bootstrap 95% confidence intervals (CIs); the dashed line indicates zero. Negative ρ indicates the expected association with neglect; higher Motricity indicates better motor function. **B**, Cross-task MEI correlations among patients with both tasks available (n = 56), showing lesion-side-specific ρ, bootstrap 95% CIs, nominal *P* values, and sample sizes. **C**, Agreement in individual classification below hand-matched fifth-percentile reference limits. Cells show counts and percentages; overall agreement and unweighted Cohen κ are reported. Stroke L indicates left-hemisphere stroke; and Stroke R, right-hemisphere stroke.

Grip-force MEIs were not significantly correlated with either clinical motor-neglect scale (all |*ρ*| < 0.16; nominal *P* ≥0.38), spatial-neglect measures, or contralesional arm Motricity Index. In contrast, after right-hemisphere stroke, tapping MEIs correlated with the Motor Neglect Scale (*ρ* = −0.640), Motor Neglect Evaluation (*ρ* = −0.586), Apples cancellation (*ρ* = −0.640), and contralesional arm Motricity (*ρ* = 0.527; all nominal *P* ≤0.007). The Motor Neglect Scale correlation was positive after left-hemisphere stroke (*ρ* = 0.487), although the adjusted lesion-side interaction was not statistically significant (nominal *P*=0.061; Figure 4, panel A; Supplementary Table S6). All clinical associations were exploratory and unadjusted for multiplicity.

### 3.6 No evidence of progressive tapping motor extinction during 30-second trials

In supportive temporal analyses, the excess contralesional bimanual deterioration in strict target-valid tap counts relative to reference participants did not increase from the first to the second 15-second interval after right-hemisphere stroke (change, −4.12 taps; 95% CI −11.03 to 2.80; Holm-adjusted *P*=0.483) or left-hemisphere stroke (2.43 taps; 95% CI −3.99 to 8.86; Holm-adjusted *P*=0.483). Results were similar for effort-valid tap counts (Supplementary Figure S3; Supplementary Table S7).

### 3.7 Right precentral lesion load is associated with grip-force motor extinction

Among patients with right-hemisphere stroke, greater precentral lesion load was associated with more severe contralesional grip-force motor extinction in both the LPBA40 (standardized *β*=-0.55, 95% CI −0.85 to −0.24; FWER-corrected *P*=0.024) and Neuromorphometrics atlases (standardized *β*=-0.56, 95% CI −0.85 to −0.27; FWER-corrected *P*=0.031; Supplementary Figure S4, panels B and C; Supplementary Table S8).

No ROI-LSM association survived FWER correction in the Mori white-matter atlas for either task, for grip-force motor extinction after left-hemisphere stroke, or for strict target-valid tapping after either lesion side. No SCCAN solution met the prespecified retention criteria for either task or hemisphere (Supplementary Table S8).

## 4. Discussion

Grip dynamometry revealed contralesional motor extinction during bimanual task execution after right-hemisphere stroke, with more than one-third of patients scoring below the hand-matched fifth-percentile reference limit. The group difference persisted at comparable unimanual strength, while grip-force motor extinction showed little association with clinical motor-neglect measures or contralesional arm motor impairment. Finger Tapping showed no significant group-level difference after Holm correction and limited concordance with grip-force motor extinction. Greater right precentral lesion load was associated with more severe grip-force motor extinction. Together, these findings support simple, accessible, reference-based bimanual grip dynamometry as a candidate screening tool for motor extinction after stroke.

### 4.1 Grip-force testing reveals motor extinction beyond unimanual motor impairment

Previous stroke studies defined motor extinction using a fixed threshold of at least 50% deterioration in contralesional counter clicking during bimanual action^7,8^. In contrast, we quantified grip-force motor extinction using a continuous index and hand-matched reference limits, accounting for physiological changes during bimanual action and variability in reference performance. Given the widespread availability of grip dynamometers, this approach offers a practical candidate screening tool, although its reliability and diagnostic accuracy require validation.

An important concern is whether motor extinction merely reflects hemiparesis, which can affect the relative contribution of each hand during bimanual force production^39,40^. However, after right-hemisphere stroke, contralesional grip force during bimanual action remained lower than in reference participants with comparable unimanual strength. Grip-force motor-extinction indices were also not significantly correlated with contralesional arm Motricity. We found no evidence that unimanual weakness alone explains contralesional grip-force motor extinction.

Grip-force motor extinction was not significantly associated with clinical motor-neglect scales or conventional visuospatial neglect measures. Whether motor extinction represents a manifestation of motor neglect or reflects partly distinct dysfunction of bimanual motor control therefore remains unresolved.

### 4.2 Motor extinction varies across motor tasks

Grip dynamometry showed stronger group-level evidence of motor extinction after right-hemisphere stroke than Finger Tapping, for which the group difference did not survive Holm correction. Nevertheless, approximately one-third of patients had tapping MEIs below the hand-matched fifth-percentile reference limit. MEIs showed little correlation across tasks, and only 3 patients were classified as abnormal on both.

Grip dynamometry measured maximal isometric force, whereas target-directed tapping combined repetitive motor output with spatial accuracy. Differences in task demands may contribute to the limited concordance, consistent with a previous case report of motor extinction during continuous bimanual drawing despite preserved discrete tapping^2^. We found no evidence that progressive fatigability contributed to tapping motor extinction during the 30-second trials. These findings caution against assuming that motor extinction detected with one task generalizes to other forms of bimanual motor performance.

### 4.3 Right precentral injury is associated with grip-force motor extinction

Our association between right precentral injury and grip-force motor extinction differs from earlier counter-clicking studies implicating right superior temporal dysfunction and temporal or parietal white matter^7,8^. Unlike those studies, which largely excluded patients with substantial motor impairment, our cohort included patients with hemiparesis. Differences in patient selection and task demands may partly explain the anatomical findings.

Precentral involvement is plausible given its role in contralesional motor output and bimanual control. Previous stroke lesion behaviour mapping studies linked posterior precentral injury to distal upper-limb impairment^41^, while experimental disruption of right primary motor cortex altered interhand coupling during bimanual movements^42^. Lesions affecting medial motor regions have also been associated with impaired bimanual coordination despite preserved unimanual dexterity^43^.

Motor and premotor neglect have been linked to distributed frontal, parietal, and subcortical networks^25,44,45^. Thus, our finding does not establish whether grip-force motor extinction shares a neural substrate with neglect or represents a distinct motor-control deficit. Moreover, because the lesion models adjusted for total lesion volume, age, and sex but not unimanual grip strength, they cannot distinguish impaired motor output from altered bimanual control. The concordant right precentral association across LPBA40 and Neuromorphometrics reflects cross-atlas consistency within the same cohort rather than independent replication, and the absence of significant left-hemisphere associations does not establish lateralization given differences in lesion coverage and sample size.

### 4.4 Strengths, limitations, and future directions

Strengths of this prospective study include within-participant comparisons of unimanual and bimanual performance, hand-matched reference limits accounting for physiological bimanual execution effects, and assessment of both group-level differences and individual abnormalities. Testing two distinct motor tasks also allowed us to examine cross-task concordance.

The single-center design and requirement for sufficient hand function to execute tasks limited generalizability, particularly to patients with severe paresis. The modest reference cohort sample size limits the precision of individual abnormality thresholds, which require external validation. Incomplete task data and differences in lesion distribution and coverage restricted statistical power and anatomical inference, particularly for the tapping task. Without crossed-hand testing, we could not distinguish hand- from space-referenced motor extinction^8^. Target-valid tapping counts combined movement frequency and spatial accuracy, which supplementary effort-valid analyses could not fully disentangle.

Future studies should establish test–retest reliability and diagnostic validity, and determine whether reference-based motor-extinction assessment identifies everyday bimanual disability and predicts recovery beyond conventional motor and neglect assessments.

## 5. Conclusion

Motor extinction after right-hemisphere stroke can be quantified using simple, reference-based bimanual grip dynamometry, revealing contralesional motor deficits not explained by unimanual weakness alone. Task-dependent abnormalities and the association with right precentral injury extend our understanding of motor extinction beyond conventional motor and neglect assessments. Future studies should establish whether grip-force motor-extinction testing identifies clinically meaningful bimanual disability and improves post-stroke assessment and neurorehabilitation planning.

## 6. Declarations

### 6.1 Ethics approval and consent to participate

The study was approved by the Ethics Committee of Eastern Switzerland (BASEC No. 2023-00545) and conducted in accordance with the Declaration of Helsinki. All participants provided written informed consent before participation.

### 6.2 Consent for publication

Not applicable.

### 6.3 Availability of data and materials

The data and analysis materials supporting the findings of this study are available from the corresponding author upon reasonable request, subject to applicable ethical approvals, institutional policies and data-protection requirements.

### 6.6 Authors’ contributions

L.S. contributed to participant screening, clinical characterisation, behavioural data collection, interpretation of results and drafting the manuscript. A.P., J.T., J.M., and M.S. contributed to participant screening, clinical characterisation, and behavioural data collection. A.P. and T.R.S. manually delineated stroke lesions on CT or MRI. M.G. reviewed the lesion delineations and corrected them following discussion with A.P. and T.R.S. and contributed to revising the manuscript. G.K. supervised clinical recruitment and study execution and contributed to study design, interpretation of results and drafting the manuscript. T.R.S. conceived and designed the study, developed the computerised paradigms, contributed to and supervised participant screening, clinical characterisation, and behavioural data collection, conducted the technical and statistical analyses, and drafted the manuscript. All authors reviewed and approved the final manuscript.

## *6.7* Acknowledgements

The authors thank all study participants and the clinical nursing and therapy staff at the Cantonal Hospital of St. Gallen for their support during recruitment.

## Supplemental Material

### Supplemental Methods

Tables S1–S8

Figures S1–S4

